# The Embodiment of Social Vulnerability: Developing a Multidimensional Index of Women’s Health Risk in India

**DOI:** 10.64898/2026.12.28.26371583

**Authors:** Bency Sebastine, Sampurna Kundu

**Affiliations:** Centre of Social Medicine and Community Health, Jawaharlal Nehru University, New Delhi, India; School of Psychology, University of Exeter, United Kingdom

**Keywords:** social vulnerability index, health inequalities, women’s health, social determinants of health

## Abstract

**Aim:** To develop a multidimensional Social Vulnerability Index (SVI) for women in India and examine its association with selected health outcomes using nationally representative survey data.

**Subject and Methods:** Data were drawn from the fifth National Family Health Survey (NFHS-5, 2019-21). Sixteen indicators representing socio-economic status, socio-demographic characteristics, agency and empowerment, and healthcare accessibility were used to construct the SVI. Principal component factor analysis identified six dimensions of vulnerability, and a composite index was rescaled to a 0-10 scale and categorised into tertiles. Associations between SVI tertiles and anaemia, underweight, diabetes, and hypertension were examined using survey-weighted logistic regression models adjusted for age and state of residence. Concentration indices were calculated to assess inequalities across the vulnerability spectrum.

**Results:** The analytical sample comprised 102,331 women aged 15-49 years. Six factors explained 57.2% of the variance in social vulnerability. Compared with the least vulnerable women, those in the most vulnerable tertile had higher odds of anaemia (AOR: 1.25, 95% CI: 1.19-1.32) and underweight (AOR: 1.81, 95% CI: 1.70-1.93). Anaemia and underweight were disproportionately concentrated among socially vulnerable women. In contrast, diagnosed and treated diabetes (AOR: 0.57, 95% CI: 0.37-0.89) and hypertension (AOR: 0.80, 95% CI: 0.63-1.02) were less frequently observed among the most vulnerable women, suggesting potential inequalities in access to diagnosis and treatment.

**Conclusion:** Social vulnerability among women in India is multidimensional and strongly associated with health inequalities. The proposed SVI provides a useful tool for identifying populations experiencing compounded social disadvantage and may support more equitable public health planning, resource allocation, and intervention targeting.

## Introduction

Health outcomes are unevenly distributed across populations, and a substantial body of scholarship has shown that social, economic, political, and environmental conditions play a decisive role in shaping patterns of health and illness. Yet despite broad consensus on the importance of the social determinants of health, these factors are not always conceptualised as risk-producing conditions in their own right. In public health discourse, they are often treated as background variables rather than as forces that systematically structure differential exposure to illness, suffering, and adverse health outcomes (Braveman and Gottlieb 2014). This paper begins from the premise that unequal social conditions generate patterned forms of vulnerability to ill health, that is, the degree to which individuals or populations are at risk of developing adverse health outcomes through socially produced disadvantage. We refer to this as *social vulnerability*, drawing attention to the ways in which structural disadvantage increases susceptibility to disease while simultaneously constraining the capacity to prevent, cope with, or respond to health risks.

A large body of evidence demonstrates that socially marginalised populations bear a disproportionate burden of disease. Importantly, this disadvantage is not confined to the poorest alone but follows a broader social gradient, with each step downward in the social hierarchy associated with worsening health (Braveman and Gottlieb 2014). Adelson (2005) draws a useful distinction between health *disparities*, the disproportionate burden of disease experienced by particular populations, and health *inequities*, which point to the underlying social, economic, cultural, and political conditions that generate those disparities. From this perspective, poor health is not an individual condition or a simple matter of healthcare access; it is produced through deprivation, exclusion, marginalisation, and unequal power. Health inequalities, in this sense, reflect broader relations of social suffering embedded in structures of domination and unequal access to material resources (Adelson 2005).

A critical implication follows that health vulnerabilities do not exist in isolation. Rather, they accumulate and interact, producing compounded effects that no single indicator can adequately capture. A person’s health risk is shaped not only by one marker of disadvantage but by the intersection and co-presence of multiple vulnerabilities. This calls for approaches that move beyond examining individual social determinants in isolation and toward frameworks that capture their cumulative effects. In climate and disaster studies, vulnerability indices are widely used to measure population susceptibility and differential capacity to respond to adverse events, an approach that offers a useful methodological template for health research (Tran et al. 2023). Yet such approaches remain underdeveloped in the health inequalities literature, particularly in the Indian context. There remains limited effort to conceptualise social disadvantage itself as a measurable form of vulnerability to adverse health outcomes.

Recent work on composite vulnerability measures begins to address this gap. Kleiman & Galvin (2021) demonstrate that vulnerability can be operationalised through the aggregation of multiple interacting risk-producing conditions into a single measure, more effectively identifying heightened vulnerability than isolated indicators can. Tran et al. (2023) show that composite Social Vulnerability Indices have been used across cancer diagnosis, treatment, survivorship, and mortality research to identify place-based disparities and target interventions where disadvantage is multidimensional. Despite this growing methodological literature, the systematic application of vulnerability index approaches to women’s health in India-where social disadvantage is structured by intersecting axes of caste, religion, gender, age, and geography, remains limited.

This paper contributes to this gap by proposing a Social Vulnerability Index (SVI) as a tool for measuring the aggregated burden of social disadvantage among women in India and examining its relationship to adverse health outcomes. Using nationally representative data from the fifth National Family Health Survey (NFHS-5, 2019-21), the paper identifies indicators of social vulnerability across four dimensions, assesses their cumulative structure, and examines differential vulnerability to anaemia, underweight, diabetes, and hypertension across India’s states and Union Territories. The SVI is not merely a technical tool of measurement but an operational expression of the paper’s theoretical argument: that unequal health outcomes emerge from the cumulative and interacting effects of social disadvantage, and that these effects become embodied in patterned forms of morbidity across populations.

### Theoretical Framework

This paper draws on three interconnected concepts of embodiment, social vulnerability, and health inequity; to explain how unequal social conditions are translated into unequal health outcomes. Together, they make it possible to connect macro-level structures of inequality with the lived, material, and measurable realities of health, and to justify the move from examining isolated determinants to measuring compounded vulnerability.

The concept of embodiment is central to this analysis. Krieger (1999) defines embodiment as the process through which people literally incorporate their social experiences biologically across the life course and express them in patterns of health, disease, and well-being. From this perspective, the body is not separate from the social world; rather, it is one of the primary sites through which social relations of power, deprivation, and discrimination are lived and made visible. Krieger’s ecosocial framework is especially useful because it emphasises that population health is shaped by societal arrangements of power and property, together with patterned inequalities in exposure, susceptibility, and access to resources. Health inequalities, in this framework, are not accidental differences between populations but the biological expression of historically produced social conditions. Embodiment thus provides a way to understand adverse health outcomes as the cumulative physiological result of social, political, and economic arrangements rather than as isolated biomedical events.

The concept of social vulnerability complements this framework by directing attention to the unequal distribution of risk. Social vulnerability refers to the degree to which individuals or populations are exposed to adverse conditions and the extent to which they possess the resources to anticipate, cope with, and recover from them. Although widely used in disaster and climate research, the concept is increasingly relevant to health because it helps move beyond a simple inventory of social determinants toward a more relational understanding of risk. In this sense, vulnerability is not an inherent characteristic of individuals or groups; it is socially produced through unequal access to material resources, infrastructure, social support, mobility, and institutional power. Tran et al. (2023) describe the Social Vulnerability Index as a composite measure incorporating multiple variables corresponding to key social determinants of health and demonstrate its utility as a risk stratification tool in disparities research.

Feminist political-economy scholarship reinforces this framework by insisting that health must be analysed within wider social relations rather than through biomedicine alone. Doyal (1995) argues that women’s health is shaped not only by biological difference but also by structured inequality in labour, resources, social value, and decision-making power. She rejects both crude universalism and crude difference, insisting instead on attention to common structures of subordination alongside differences shaped by class, caste, religion, and geopolitical location. This perspective is particularly important in the Indian context, where women’s health vulnerabilities are structured by intersecting and historically entrenched inequalities. Adelson (2005) formulation of the ‘embodiment of inequity’ is similarly instructive: her argument that political, economic, and social disadvantage becomes lived as disease, disability, and premature death helps clarify how structural inequality and bodily outcomes are connected.

A key premise unifying these concepts is that social vulnerabilities do not operate in isolation but accumulate and interact, such that a woman who is poor, uneducated, rural, belongs to a marginalised caste, lacks property and financial autonomy, and faces restricted mobility carries a burden of disadvantage that is qualitatively greater than the sum of its parts. It is precisely this compounding logic that motivates the construction of an index rather than the analysis of individual determinants. This logic is further complicated by India’s position within an unfinished epidemiological transition (Reddy and Yusuf 1998; Omran 2005), in which pre-transition burdens rooted in poverty and undernutrition, anaemia and underweight, remain concentrated among the most vulnerable, even as post-transition non-communicable diseases, diabetes and hypertension, rise across the population. Crucially, the measured prevalence of treated NCD cases is paradoxically lower among the most vulnerable, not because they are protected, but because diagnosis and treatment access are themselves structured by social disadvantage. Embodiment thus operates at both stages of the transition simultaneously: inequalities get ‘under the skin’ through deprivation and undernutrition among the most vulnerable, while remaining invisible in clinical records through denied access to diagnosis and care. The SVI is designed to capture all three dimensions of this vulnerability, to disease, to recognition, and to care, dimensions that no single determinant or epidemiological stage can adequately describe (**Figure 1**).

**Figure 1.**
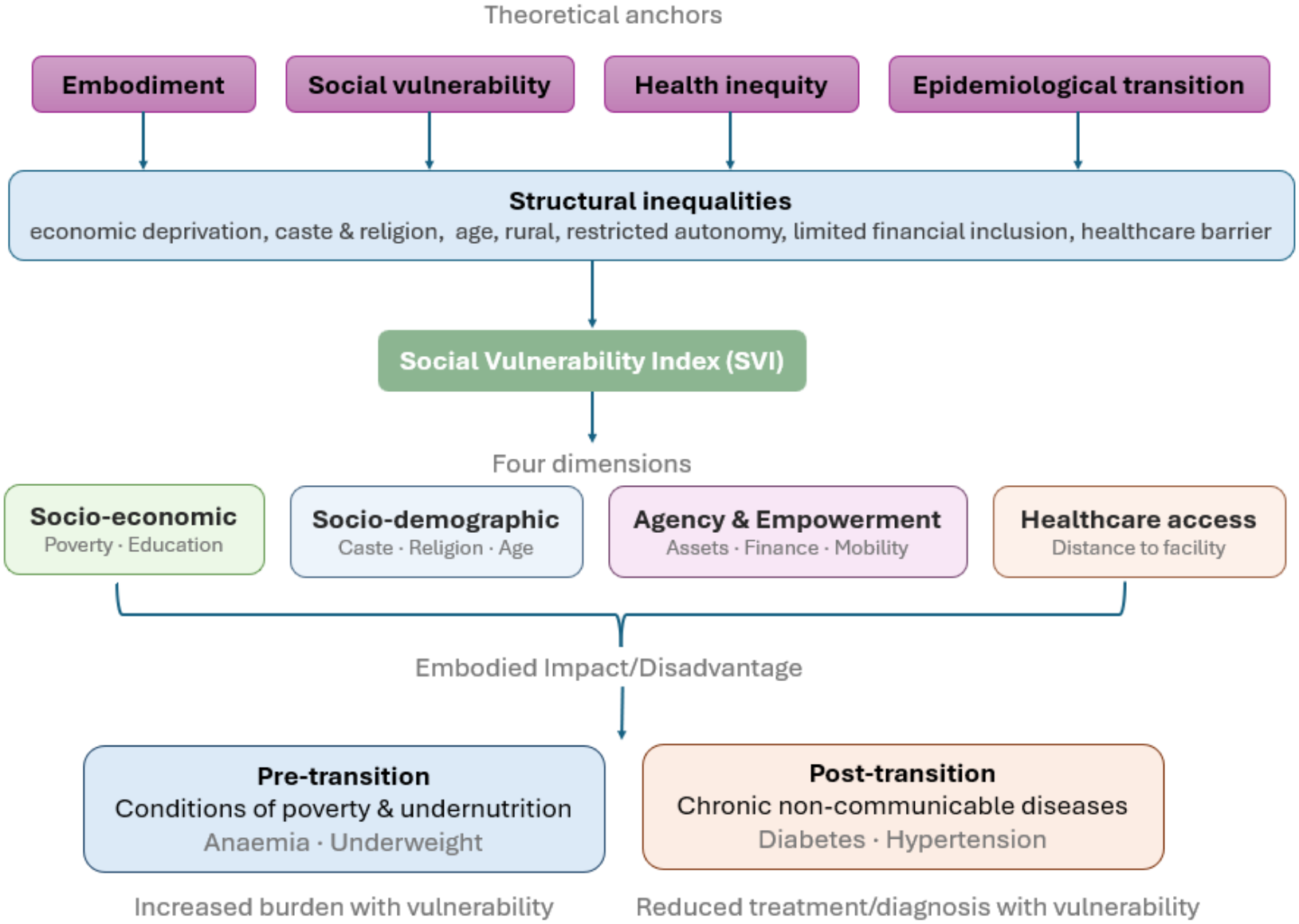
Conceptual Framework of the study

## Data and Methods

### Data source

This study draws on data from the fifth round of the National Family Health Survey (NFHS-5), conducted across India during 2019-21. NFHS-5 is a large-scale, nationally representative multi-round household survey carried out under the aegis of the International Institute for Population Sciences (IIPS), Mumbai, in collaboration with ORC Macro and the East-West Center, and funded by USAID with supplementary support from UNICEF. The fifth round covered 707 districts. Owing to COVID-19, fieldwork was completed in two phases: Phase I (June 2019-January 2020) covered 17 states and UTs, and Phase II (January-April 2021) covered 11 states and UTs. Seventeen field agencies collected data from 636,699 households and 724,115 women aged 15-49 years (IIPS 2022). All analyses incorporated individual sampling weights applied throughout.

#### Analytical sample

Of the 724,115 women interviewed in NFHS-5, several indicators selected for the Social Vulnerability Index (SVI), including measures of agency, empowerment, asset ownership, financial inclusion, and mobility restrictions, were collected only from eligible respondents through questionnaire skip patterns. Consequently, these variables exhibited substantial structural missingness arising from survey design rather than conventional item non-response. Additional missingness due to non-response was relatively low for caste (4.79%) and religion (1.24%). Because the objective of the study was to construct a multidimensional index incorporating all sixteen indicators, a complete-case approach was adopted, retaining women with valid responses on every SVI component. The final analytical sample comprised 102,331 women across all 36 states and Union Territories. Given that missingness was largely attributable to questionnaire design, complete-case analysis was considered the most appropriate strategy for ensuring consistent measurement of vulnerability across all included respondents.

### Measures and Index construction

#### Social Vulnerability Index

The Social Vulnerability Index (SVI) was constructed to capture multidimensional disadvantage among women in India. Drawing on established vulnerability frameworks (Cutter et al. 2003; Blaikie et al. 2014), four dimensions of social disadvantage were operationalised: (1) Socio-Economic Status, (2) Socio-Demographic Category, (3) Agency and Empowerment, and (4) Healthcare Accessibility. Sixteen binary indicators from NFHS-5 were selected to represent these dimensions (Table 1), each coded 1 to denote the vulnerable category and 0 otherwise. Responses of ‘don’t know’, ‘not applicable’, and refused were set to missing prior to analysis. Full variable codes and coding decisions are provided in the Supplementary file (Table S1).

**Table 1:** Description of indicators used in the Social Vulnerability Index, NFHS-5 (2019-21)

| **Dimension** | **Indicator** |
|---|---|
| **Socio-Economic Status** | % women in poor wealth quintile |
|  | % women currently not working |
|  | % women with < 10 years of education |
| **Socio-Demographic Category** | % women belonging to SC/ST |
|  | % women from religious minority (non-Hindu) |
|  | % women widowed/divorced/separated |
|  | % women aged below 18 years |
|  | % women in rural areas |
| **Agency and Empowerment** | % women not owning a house |
|  | % women not owning land |
|  | % women without own bank account |
|  | % women without own mobile phone |
|  | % women with no money to use on own |
|  | % women not allowed to go to market alone |
|  | % women not allowed to visit health facility alone |
| **Healthcare Accessibility** | % women reporting distance to facility as a big problem |

*Note:* All indicators dichotomized: 1 = vulnerable, 0 = not vulnerable. Four dimensions capture distinct axes of social disadvantage. Full NFHS-5 variable codes and coding rationale provided in Supplementary Table S1.

Although the indicators used to construct the SVI were binary, principal component approaches have been widely used in demographic and public health research to derive composite measures of socioeconomic disadvantage, including wealth indices and vulnerability indices. The objective of the analysis was not to identify latent psychological constructs but to reduce multiple correlated dimensions of disadvantage into a parsimonious composite measure. Given the large sample size and the exploratory nature of the index, principal component factor analysis was considered an appropriate and interpretable method for summarising multidimensional social vulnerability (Filmer and Pritchett 2001; Vyas and Kumaranayake 2006).

#### Factor Analysis for SVI construction

A principal component factor analysis was conducted on the 16 binary indicators. Pre-analysis diagnostics confirmed model suitability: KMO = 0.584 and Bartlett’s test of sphericity (p < 0.001), indicating that the correlation matrix was sufficiently distinct from an identity matrix for factor analysis to proceed (full KMO results by variable are reported in Supplementary **Table S2**). Six factors with eigenvalues exceeding 1.0 were retained (**Figure S1**), jointly explaining 57.22% of total variance. Varimax rotation with Horst normalization was applied; loadings below |0.30| were suppressed (Merenda 1997). The full rotated factor loading matrix is presented in Supplementary **Table S4**. In this factor analysis (PCA method) where we have derived six factors (eigen values > 1) after varimax rotation, the index has been expressed as a linear combination of the factor scores and its weights

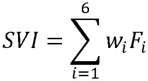

where 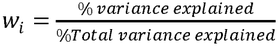 and *F*_*i*_*’s* are the factor scores.

The raw SVI was then linearly rescaled to a 0-10 scale for interpretability:

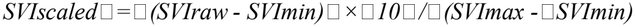

A score of 0 indicates the least socially vulnerable individual in the sample and 10 the most vulnerable. The rescaled SVI was then categorized into tertiles to define three vulnerability groups: least vulnerable, moderately vulnerable, and most vulnerable. The distribution of the SVI across the analytical sample is shown in Supplementary **Figure S2**.

### Health outcomes

Four health outcomes were examined to assess the criterion validity of the SVI and to explore how social vulnerability relates to distinct disease burdens across India’s epidemiological transition. Each outcome was coded as a binary variable (1 = outcome present, 0 = absent), with missing responses excluded.

#### Anemia

Haemoglobin levels were measured from capillary blood samples collected during the survey. Women with haemoglobin below 12 g/dL were classified as anaemic (coded 1), encompassing mild, moderate, and severe anaemia combined. Women at or above 12 g/dL were coded 0.

#### Underweight

The respondent’s measured mass (weight) and height at the time of the interview were used to calculate body mass index (BMI). The SECA 874 U digital scale was used to measure weight, while the SECA 213 stadiometer was used to measure height. Underweight (18.5 kg/m2), normal (18.5-24.9 kg/m2), and obese/overweight (25 kg/m2) were the outcomes of dividing body weight by square of body height, or BMI. We coded underweight as 1 and 0 otherwise.

#### Diabetes

A finger-stick blood sample was used to measure random blood glucose using an Accu-Chek Performa glucometer and glucose test strips. Diabetics were defined as those with a random blood glucose level of 200 mg/dl or higher along with under treatment, and was coded as 1 else 0.

#### Hypertension

Using an OMRON Blood Pressure Monitor (HEM-7113 model), trained healthcare professionals took each woman’s blood pressure three times at five-minute intervals in accordance with the recommended technique for recording readings. The mean of the three systolic and diastolic readings was used to estimate the final blood pressure value. Individual having a diastolic blood pressure of 90 mm Hg or more and a systolic blood pressure of less than 140 mm Hg and under treatment, it is considered hypertension and is coded as 1 or 0.

### Statistical analysis

Weighted proportions were used to describe sample characteristics across the 16 SVI indicators, applying NFHS-5 sampling weights. To examine the association between social vulnerability and health outcomes, binary logistic regression models were estimated for each of the four outcomes, with SVI tertile as the primary exposure variable (least vulnerable as the reference category). Models were adjusted for age group (five-year groups) and state of residence to account for the demographic and geographic structure of the sample. Results are reported as odds ratios (ORs) with 95% confidence intervals and statistical significance assessed at p < 0.05. Adjusted predicted probabilities of each health outcome by SVI tertile were estimated using the *margins* command post-estimation to facilitate direct interpretation.

To quantify socioeconomic inequality in the distribution of each health outcome across the vulnerability spectrum, the Wagstaff-normalised concentration index was computed using the continuous SVI (0-10) as the ranking variable (Wagstaff et al. 2003). The concentration index (CI) measures the degree to which a health outcome is concentrated among the more or less vulnerable: a positive CI indicates that the burden is disproportionately concentrated among the most vulnerable (pro-vulnerable), while a negative CI indicates concentration among the least vulnerable (pro-affluent), which, for treated NCD outcomes, reflects differential access to diagnosis and care rather than differential underlying disease risk. Bounded limits (0,1) were applied following Wagstaff normalization.

To describe geographic variation in social vulnerability, weighted mean SVI scores were computed for each of the 36 states and UTs and ranked to produce a national vulnerability profile. All analyses were conducted in Stata 17.0.

## Results

The sample of women of age group ranging is from 15 to 49. The sample characteristics of the indicators taken for SVI are provided in **Table 2**. The dimension of SES has 38.5% of women from poor households, 74.8% of women not working and around 59% have less than 10 years of education.

**Table 2:** Sample characteristics by SVI indicators.

| **Dimension** | **Indicator** | **Category** | **N (unweighted)** | **%\* (weighted)** |
|---|---|---|---|---|
| **Socio-Economic Status** | Poor household (bottom 2 wealth quintiles) | Non-poor | 59,220 | 61.8 |
|  |  | *Poor* | 43,111 | **38.2** |
|  | Currently not working | Working | 26,978 | 25.6 |
|  |  | *Not working* | 75,353 | **74.4** |
|  | Less than 10 years of education | ≥ 10 years | 40,171 | 40.9 |
|  |  | *< 10 years* | 62,160 | **59.1** |
| **Socio-Demographic Category** | Scheduled Caste or Scheduled Tribe | OBC/Other | 61,642 | 67.1 |
|  |  | *SC/ST* | 40,143 | **32.3** |
|  | Religious minority (non-Hindu) | Hindu | 79,680 | 83.1 |
|  |  | *Minority religion* | 22,651 | **16.9** |
|  | Widowed, divorced, or separated | Married/never married/cohabiting | 97,879 | 95.6 |
|  |  | *Widowed/divorced/separated* | 4,452 | **4.4** |
|  | Age below 18 years | 18 years and above | 92,032 | 89.9 |
|  |  | *Below 18 years* | 10,299 | **10.1** |
|  | Rural residence | Urban | 25,402 | 32.1 |
|  |  | *Rural* | 76,929 | **67.9** |
| **Agency and Empowerment** | Does not own house | Owns house | 46,987 | 42.7 |
|  |  | *Does not own house* | 55,344 | **57.3** |
|  | Does not own land | Owns land | 36,725 | 32.1 |
|  |  | *Does not own land* | 65,606 | **67.9** |
|  | Does not have own bank account | Has bank account | 80,403 | 78.8 |
|  |  | *No bank account* | 21,928 | **21.3** |
|  | Does not have own mobile phone | Has mobile phone | 55,359 | 53.8 |
|  |  | *No mobile phone* | 46,972 | **46.2** |
|  | No money to decide on own use | Has money to use | 51,391 | 51.2 |
|  |  | *No money* | 50,940 | **48.9** |
|  | Not allowed to go to market alone | Allowed | 94,034 | 90.7 |
|  |  | *Not allowed* | 8,297 | **9.3** |
|  | Not allowed to visit health facility alone | Allowed | 96,415 | 93.7 |
|  |  | *Not allowed* | 5,916 | **6.3** |
| **Healthcare Accessibility** | Distance to health facility a big problem | Not a big problem | 76,201 | 77.3 |
|  |  | *Big problem* | 26,130 | **22.7** |

*Note:* N = unweighted sample count; % = weighted proportion (sampling weights v005/1,000,000). Vulnerable category (coded 1) for each indicator. \* Weighted proportions. Sample restricted to women with complete data on all 16 SVI indicators (102,331 of 724,115 women in the full NFHS-5 women’s dataset). SC/ST = Scheduled Caste/Scheduled Tribe.

### Geographic Distribution of Social Vulnerability

State- and UT-level mean SVI scores ranged from 1.88 (Goa) to 3.23 (Nagaland) on the 0-10 scale (Table S5, Figure 2). Least vulnerable states (SVI 1.88-2.31) were concentrated in southern India and selected northern states and union territories. Most vulnerable states (SVI 2.89-3.23) were predominantly in West Bengal, and the states of Nagaland, Mizoram, Tripura, and Meghalaya, and Lakshadweep, reflecting the intersection of Factor 5 (labour and marital vulnerability) and Factor 6 (social marginalisation by caste and religion) in these populations.

**Figure 2.**
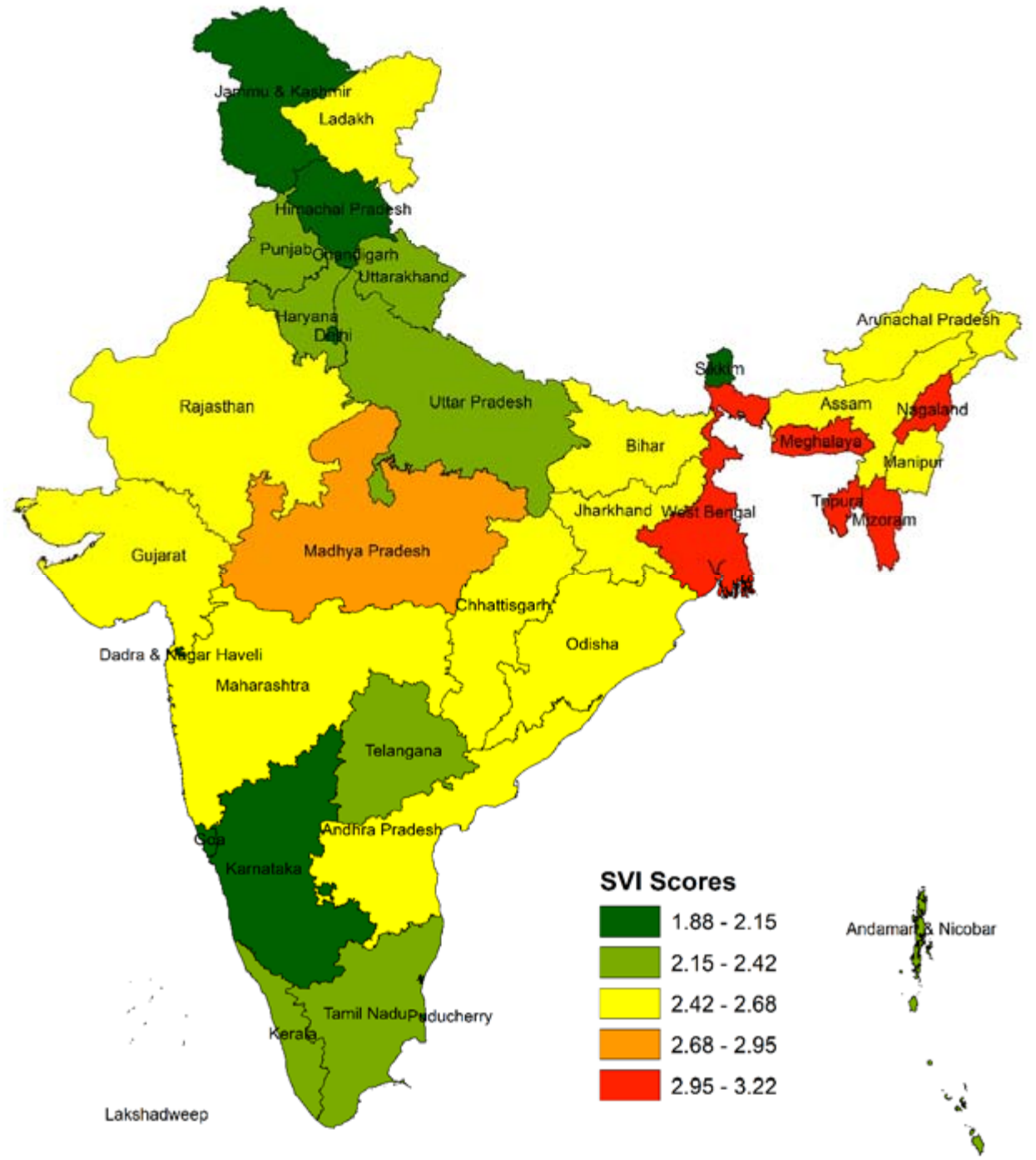
Mean SVI scores across Indian states NFHS-5 (2019-21)

### Association between Social Vulnerability and Health Outcomes

Table 3 presents the weighted prevalence of each health outcome by SVI tertile. Anaemia prevalence increased monotonically with vulnerability: 52.2% (least vulnerable), 56.0% (moderately vulnerable), and 59.7% (most vulnerable; design-based F=86.67, p<0.001). Underweight showed the steepest social gradient, rising from 13.9% to 19.2% to 24.6% across tertiles (F=308.02, p<0.001). In contrast, diabetes treatment prevalence declined with vulnerability, 82.1%, 83.6%, and 74.3% respectively (F=3.61, p=0.028), as did hypertension treatment prevalence (78.2%, 77.7%, 74.6%; F=2.97, p=0.051). This inverse pattern is consistent with a healthcare access gradient, whereby socially vulnerable women may be less likely to receive diagnosis and treatment despite potentially substantial underlying disease burden.

**Table 3:** Prevalence of health outcomes by Social Vulnerability Index tertile.

| **Health Outcome** | **Least Vulnerable %** | **Moderately Vulnerable %** | **Most Vulnerable %** | **Overall %** |
|---|---|---|---|---|
| **Anaemia (Hb < 12 g/dL)** | 52.2 | 56.0 | 59.7 | 55.9 |
| *Design-based F (p-value)* |  |  |  | *F=86.67, p<0.001* |
| **Underweight (BMI < 18.5 kg/m²)** | 13.9 | 19.2 | 24.6 | 19.0 |
| *Design-based F (p-value)* |  |  |  | *F=308.02, p<0.001* |
| **Diabetes (diagnosed + under treatment)** | 82.1 | 83.6 | 74.3 | 80.8 |
| *Design-based F (p-value)* |  |  |  | *F=3.61, p=0.028* |
| **Hypertension (diagnosed + under treatment)** | 78.2 | 77.7 | 74.6 | 77.7 |
| *Design-based F (p-value)* |  |  |  | *F=2.97, p=0.051* |

*Note:* Weighted proportions. Design-based F-statistic with survey design correction. N: anaemia=97,491; underweight=98,840; diabetes=1,593; hypertension=4,518 (sub-samples with biomarker data).

**Table 4** presents adjusted ORs from logistic regression models controlling for age group and state. Compared to the least vulnerable tertile, moderately and most vulnerable women had significantly higher odds of anaemia (OR=1.13, CI: 1.08-1.18; OR=1.25, CI: 1.19-1.32 respectively) and underweight (OR=1.42, CI: 1.34-1.51; OR=1.81, 95% CI: 1.70-1.93). These associations represent a clear dose-response gradient consistent with social causation.

**Table 4:**
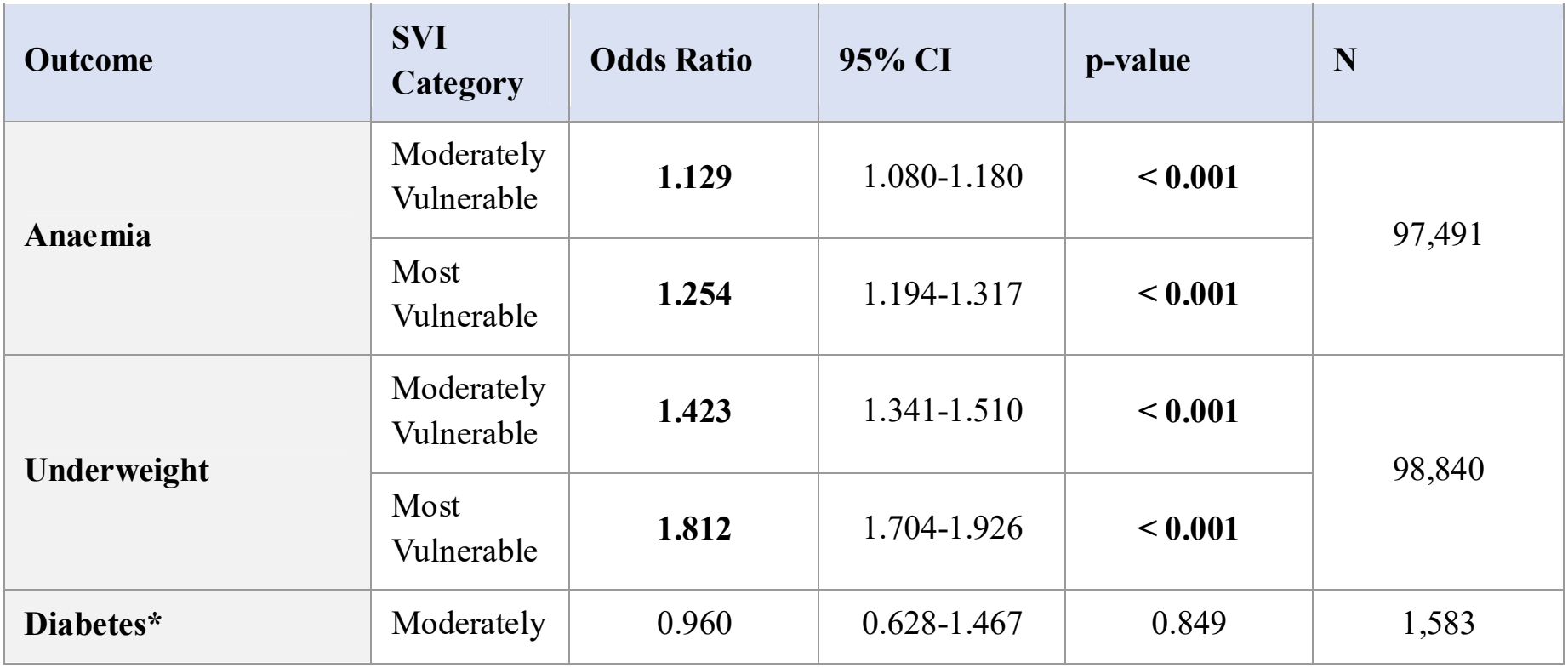
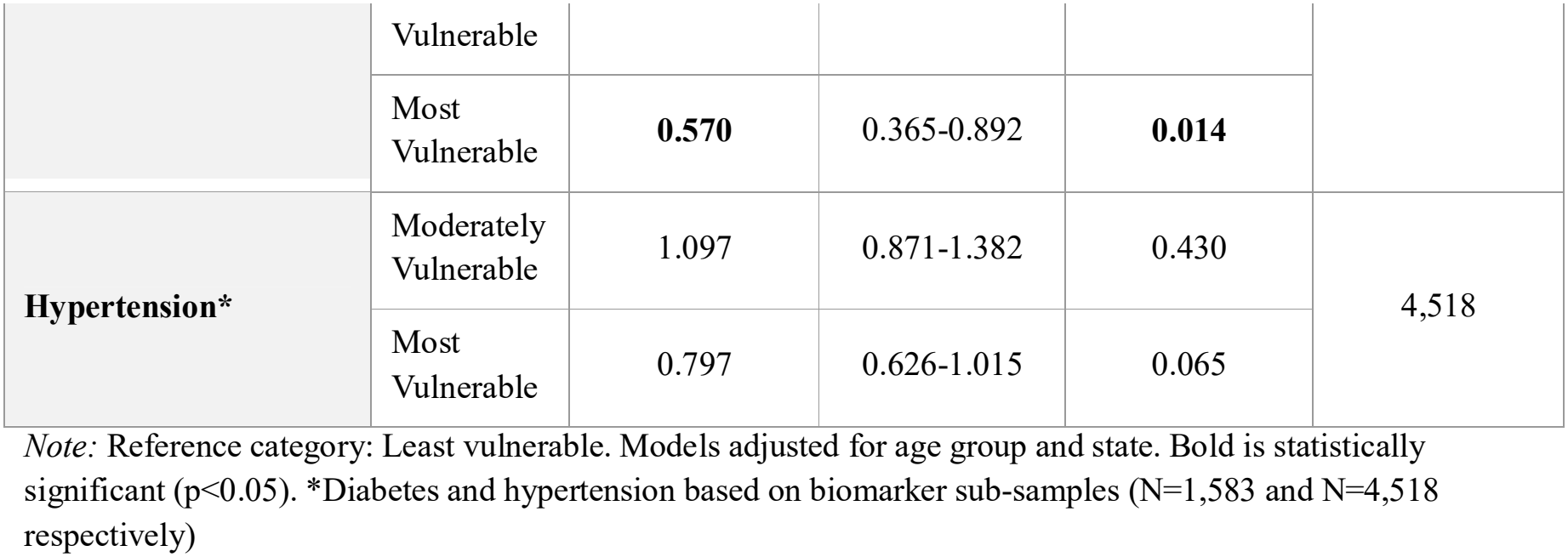
Adjusted odds ratios for health outcomes by Social Vulnerability Index tertile.

| **Outcome** | **SVI Category** | **Odds Ratio** | **95% CI** | **p-value** | **N** |
|---|---|---|---|---|---|
| **Anaemia** | Moderately Vulnerable | **1.129** | 1.080-1.180 | **< 0.001** | 97,491 |
|  | Most Vulnerable | **1.254** | 1.194-1.317 | **< 0.001** |  |
| **Underweight** | Moderately Vulnerable | **1.423** | 1.341-1.510 | **< 0.001** | 98,840 |
|  | Most Vulnerable | **1.812** | 1.704-1.926 | **< 0.001** |  |
| **Diabetes\*** | Moderately Vulnerable | 0.960 | 0.628-1.467 | 0.849 | 1,583 |
|  | Most Vulnerable | **0.570** | 0.365-0.892 | **0.014** |  |
| **Hypertension\*** | Moderately Vulnerable | 1.097 | 0.871-1.382 | 0.430 | 4,518 |
|  | Most Vulnerable | 0.797 | 0.626-1.015 | 0.065 |  |

*Note:* Reference category: Least vulnerable. Models adjusted for age group and state. Bold is statistically significant (p<0.05). \*Diabetes and hypertension based on biomarker sub-samples (N=1,583 and N=4,518 respectively)

For diabetes, most vulnerable women had significantly lower odds of being classified as diabetic cases (OR=0.57, CI: 0.36-0.89, p<0.05), while moderately vulnerable women showed no significant difference (OR=0.96, p0.849). For hypertension, neither tertile comparison reached statistical, though the directional pattern mirrored diabetes. These findings are consistent with the access bias interpretation: the case definition requires both diagnosis and treatment, systematically undercounting NCD burden in the most socially vulnerable groups.

### Concentration Analysis

**Table 5** presents the Wagstaff-normalised concentration indices for each health outcome, using the continuous SVI as the ranking variable. The concentration indices for anaemia (0.078, p<0.001) and underweight (0.176, p<0.001) are positive, confirming that the burden of these conditions is disproportionately concentrated among the most socially vulnerable women. The index for underweight is notably large, indicating a steep social gradient. In contrast, the concentration indices for diabetes (-0.123, p=0.001) and hypertension (−0.054, p=0.009) are negative, indicating that treated NCD cases are concentrated among the least vulnerable (more affluent) women consistent with the diagnosis and treatment access gradient discussed above.

**Table 5:** Wagstaff-normalised concentration indices of health outcomes across the Social Vulnerability Index.

| **Health Outcome** | **Wagstaff Norm. CI** | **Std. Error** | **p-value** | **Interpretation** |
|---|---|---|---|---|
| **Anaemia** | **0.078** | 0.004 | **< 0.001** | Pro-vulnerable |
| **Underweight** | **0.176** | 0.005 | **< 0.001** | Pro-vulnerable (strong) |
| **Diabetes** | **−0.123** | 0.037 | **0.001** | Pro-affluent (access bias) |
| **Hypertension** | **−0.054** | 0.021 | **0.009** | Pro-affluent (access bias) |

*Note:* Positive CI = health burden concentrated among most vulnerable (pro-vulnerable); negative CI = concentrated among least vulnerable (pro-affluent), reflecting diagnosis/treatment access bias for NCDs. Ranking variable: continuous SVI (0-10). Bounded limits (0,1) applied

## Discussion

This study developed a multidimensional Social Vulnerability Index for women in India using NFHS-5 data and demonstrated its value in explaining variation in selected health outcomes. A central finding is that social vulnerability among women in India is not a single linear continuum of deprivation. Rather, it is structured through multiple, overlapping and intersecting axes: property deprivation, socio-economic disadvantage, mobility restriction, financial exclusion, labour and marital instability, and identity-based marginalisation. This finding aligns with the broader body of scholarship showing that health inequalities are produced through clustered and interacting forms of disadvantage rather than through isolated determinants considered one at a time (Doyal 1995; Braveman and Gottlieb 2014; Mahapatro et al. 2021).

In this sense, the SVI proposed in this paper is not merely a descriptive statistical tool, but an operational way of capturing the fact that vulnerability is cumulative, relational and socially produced. Recent work on vulnerability metrics supports this conjecture even as (Saulsberry et al. 2023) show that multidimensional vulnerability measures can outperform conventional indices in explaining variation in public health outcomes. On the other hand, (Valentin et al. 2025) argue that single socioeconomic indicators are too limited to capture the complexity of social produced risk. Together, these studies support the methodological premise of this paper, in saying that cumulative vulnerability should be measured through a composite framework rather than inferred from one or two isolated indicators (Saulsberry et al. 2023; Valentin et al. 2025).

The geographical distribution of SVI also offers an important contribution. The analysis reveals a cluster of high vulnerability in the Northeastern states that is not fully captured by the usual developmental narrative centered on the EAG states. In public policy discourse, disadvantage is often associated with the Hindi heartland, especially Uttar Pradesh, Bihar, Rajasthan, and Madhya Pradesh. Our findings paint a different picture, one that is more nuanced and differentiated. Although these states remain disadvantaged on conventional indicators such as poverty and education, vulnerability in the Northeast appears to be shaped more strongly by identity-based marginalization, such as caste and religion. This is a significant takeaway as it shows that regional health disadvantage in India cannot be reduced to a single developmental hierarchy. State level analyses of social determinants have similarly shown that progress at the national level can coexist with persistent subnational inequalities, especially among rural and ST/SC populations (Cowling et al. 2014).

This regional pattern also supports an intersectional interpretation of vulnerability. Roy et al. (2020) argue that health disparities in India are best understood through the interaction of gender, education, and region rather than through single axis explanations. Mahapatro et al. (2021) similarly show that class, caste and gender combine to shape healthcare disadvantage in ways that are obscured when they are examined separately. This study extends this line of reasoning by showing that women’s vulnerability across states is organized through multiple intersecting disadvantages whose combinations vary regionally. Vulnerability, therefore, is not simply additive, it is context specific and compounded.

The associations between SVI and health outcomes were not uniform across different health outcomes. For undernutrition-related outcomes, particularly anemia and underweight, the study finds a clear pro-vulnerable gradient. Both prevalence and odds ratios increase across SVI tertiles, suggesting a dose-response relationship in which worsening social vulnerability is associated with worsening nutritional status. The concentration index for underweight is among the highest reported for nutritional outcomes in India, underscoring the depth of inequality. This pattern is strongly consistent with literature on social determinants of health in India. Cowling et al. (2014), for example, identify child undernutrition, unimproved sanitation, and biomass fuel exposure as persistent major social determinants across Indian states, indicating that nutritional disadvantage is embedded in broader material and environmental deprivation. More generally, Public Health literature has long shown that nutrition, living conditions, sanitation, and social exclusion shape morbidity in patterned ways across populations (Braveman and Gottlieb 2014).

The concentration of underweight among the most vulnerable is especially important because it demonstrates one of the clearest ways in which social disadvantage becomes embodied. (Krieger 1999) concept of embodiment is instructive here: health inequalities are not merely associated with social conditions but are literally incorporated biologically across life course and expressed in patterned forms of disease and debility. (Adelson 2005) similarly argues that poor health should be understood as the “embodiment of inequity”, that is, as the lived consequence of broader social, political and economic marginalization. A biosocial perspective on gender and health makes the same point in another register by insisting that bodily outcomes should not be read as simply biological facts, but as product of interacting social and biological processes (Springer et al. 2012). In this study, the strong gradient in anemia and underweight suggests that nutritional deprivation is one of the most visible pathways through which structured disadvantage becomes materially inscribed on women’s bodies.

The findings for diabetes and hypertension required a more nuanced interpretation. In contrast to the undernutrition outcomes, the most socially vulnerable women appear less likely to be recorded as positive cases for these NCDs. This should not be understood as evidence that social vulnerability protects against chronic disease. Rather, this paradoxical inverse pattern of lower odds of a positive case among the most vulnerable women likely reflects a well-recognized limitation of treatment-based case definitions in population health surveys: diagnosis requires healthcare contact, and treatment requires sustained access, both of which are systematically less available to socially disadvantaged populations. Although the present data cannot directly distinguish lower disease prevalence from under-detection, the observed pattern aligns with extensive evidence demonstrating socioeconomic inequalities in access to screening, diagnosis, and treatment in India. Chronic health conditions such as diabetes and hypertension depend heavily on contact with the healthcare system for diagnosis, and sustained treatment depends on continued access to screening, medicines, transport, and follow-up.

This interpretation is strongly supported by literature on inequities in access in India. (Baru et al. 2010) show that health inequities operate not only through caste, class, gender and region, but also through unequal availability, utilization, and affordability of services. They document weak public provisioning, heavy private dependence, and high out of pocket burdens, all of which disproportionately affect poorer and socially marginalized groups. (Acharya 2018) similarly argues that health inequity in India must be understood through the lens of social exclusion, since access is shaped not only by infrastructure and affordability but also by social identity, provider behaviour, and the wider enabling environment. Taken together, these studies suggest that lower recorded prevalence of diabetes and hypertension among highly vulnerable women likely reflects under-detection and unmet need rather than genuinely lower morbidity (Baru et al. 2010; Acharya 2018).

This point may be stated more sharply: invisibility within systems of diagnosis is itself a form of inequity. Brignone et al. (2024) show that area level social vulnerability is positively associated with multiple forms of self-reported social need, but that this association varies by domain and that community level vulnerability does not map neatly onto individual level observed need. This caution is useful in interpreting the findings of this study. The inverse gradient for diagnosed NCDs does not weaken the importance of social vulnerability; rather, it suggests that some outcomes are more readily captured by existing survey and health systems than others. Nutrition related outcomes may be more directly visible as expressions of deprivation, whereas chronic disease prevalence is filtered through access to screening, diagnosis, and treatment.

The emergence of mobility restriction as a distinct factor is also substantively important. That this factor loads almost entirely on whether women are permitted to go to the market or health facility alone suggests that gendered restrictions on movement are not merely cultural background conditions but active constraints on health-related autonomy. Mobility shapes access to food, care, information, income, and social support. A relational approach to gender is useful here because it treats gender not as a fixed demographic variable but as a structure organizing access to resources and power (Springer et al. 2012). Doyal (1995) feminist political-economy perspective further helps explain why women’s health cannot be understood apart from socially organized inequalities in labour, autonomy, and material resources. The fact that mobility restriction emerges as an independent axis of vulnerability suggests that gendered control over movement may be one of the clearest actionable pathways through which poor health is produced.

This study also contributes to the wider Indian literature on health inequalities by addressing that gap identified in previous reviews. Bhan et al. (2016) note that even though research on health inequalities in India has expanded substantially since the 1990s, much of it remains descriptive and focused on single markers such as wealth, education and gender. This study moves beyond that pattern in two distinct ways. Firstly, it integrated multiple axes of disadvantage into a cumulative measure of vulnerability. Secondly, it links that measure to specific health outcomes across the States and Union Territories of India. In doing so, this study helps bridge that gap between documenting disparity and operationalizing compounded vulnerability for policy use.

Furthermore, the findings of this study have direct policy relevance. The SVI can serve as a targeting tool for welfare programmes, health interventions, and social protection schemes. The concentration of vulnerability in specific states and the strong gradient in undernutrition suggest that public health planning should be more explicitly differentiated by region and by type of disadvantage. States in the highest vulnerability tertile, including those in Northeast cluster, warrant focused attention rather than being obscured by more conventional narratives of backwardness. At the same time, the NCD findings caution against relying on diagnosed prevalence alone when planning interventions and allocating resources. Vulnerable women may be least visible in health data precisely because they are least connected to the system of diagnosis and treatment. Finally, the identification of mobility restriction (Factor 3), as a separate axis of disadvantage which loaded almost entirely on whether women are allowed to go to the market or health facility alone, is critical. It suggests an especially actionable domain for interventions and community-level efforts to expand women’s autonomy, reduce barriers to movement, and shift gender norms, and may have effects across multiple health outcomes.

## Limitations

Several limitations should be noted. First, the analytical sample was restricted to women with complete information on all sixteen SVI indicators. This substantially reduced the sample size because several agency and empowerment variables were administered only to eligible respondents through NFHS-5 skip patterns. Consequently, the analytical sample may not be fully representative of all women interviewed in NFHS-5. However, the majority of missingness reflected structural survey design rather than participant non-response, and complete-case analysis was necessary to ensure that all dimensions of vulnerability were measured consistently for every respondent included in index construction. Future research could explore alternative index specifications using indicators available for the full NFHS sample and compare resulting vulnerability profiles.

Moreover, the construction of a composite index necessarily involves decisions about indicator selection and weighting, and alternative specifications may generate somewhat different vulnerability profiles. Finally, while the SVI captures multiple axes of disadvantage, it cannot fully encompass all dimensions of lived social vulnerability, particularly those related to stigma, discrimination, and local institutional contexts that are more difficult to quantify.

## Conclusion

Taken together, these findings suggest that social vulnerability offers a powerful framework for understanding unequal health outcomes among women in India. The study shows that vulnerability is multidimensional, regionally differentiated, and consequential for health in ways that vary by outcome type. For anemia and underweight, the relationship is direct and strongly graded; for diabetes and hypertension, the apparent inverse pattern reveals the hidden effects of unequal diagnosis and constrained access to care. In both cases, however, the broader conclusion remains the same: health inequalities are not random variations, but the embodied outcomes of socially structured disadvantage.

## Data Availability

The data underlying this study are publicly available from the Demographic and Health Surveys (DHS) Program. NFHS-5 (2019-21) datasets can be accessed upon registration and approval through the DHS Program website (https://dhsprogram.com/data/available-datasets.cfm). The datasets analysed during the current study are available from the DHS Program and are not owned by the authors.

## Declarations

### Funding

This research received no specific grant from any funding agency in the public, commercial, or not-for-profit sectors.

### Conflicts of Interest/Competing Interests

The authors declare that they have no competing interests.

### Ethics Approval

This study is based on secondary analysis of anonymised data from the fifth National Family Health Survey (NFHS-5, 2019-21). Ethical approval for NFHS-5 was obtained by the implementing agencies, and informed consent was obtained from all participants prior to data collection. As the present study involved analysis of publicly available de-identified secondary data, additional ethical approval was not required.

### Consent to Participate

Informed consent was obtained from all participants by the NFHS-5 survey implementing agencies prior to data collection.

### Consent for Publication

Not applicable.

### Code Availability

All statistical analyses were conducted using Stata 17.0. The complete analysis code, including data cleaning, index construction, and statistical modelling scripts, will be made publicly available through a GitHub repository upon publication.

### Authors’ Contributions

BS and SK conceptualised the study, conducted the analyses, interpreted the findings, and drafted the manuscript. All authors reviewed and approved the final manuscript.

## Notes

### Competing Interest Statement

The authors have declared no competing interest.

### Author Declarations

The data underlying this study are publicly available from the Demographic and Health Surveys (DHS) Program. NFHS-5 (2019-21) datasets can be accessed upon registration and approval through the DHS Program website (https://dhsprogram.com/data/available-datasets.cfm).

