## Supplementary information and figures for "The Embodiment of Social Vulnerability: Developing a Multidimensional Index of Women’s Health Risk in India"

### Measures and Index Construction

#### Social Vulnerability Index

The Social Vulnerability Index (SVI) captures multidimensional disadvantage among women in India across four dimensions: (1) Socio-Economic Status, (2) Socio-Demographic Category, (3) Agency and Empowerment, and (4) Healthcare Accessibility. Sixteen binary indicators were selected from NFHS-5 (Table 1), each coded 1 for the vulnerable category and 0 otherwise, with 'don't know' and missing responses set to missing.

**Table S1:** Description of indicators used in the Social Vulnerability Index, NFHS-5 (2019–21)

| **Dimension** | **Indicator** | **NFHS-5 Variable** |
| --- | --- | --- |
| **Socio-Economic Status** | % women in poor wealth quintile (bottom 2 quintiles) | *v190* |
|  | % women currently not working | *v714* |
|  | % women with < 10 years of education | *v133* |
| **Socio-Demographic Category** | % women belonging to SC/ST | *s116* |
|  | % women from religious minority (non-Hindu) | *v130* |
|  | % women widowed/divorced/separated | *v501* |
|  | % women aged below 18 years | *v012* |
|  | % women in rural areas | *v102* |
| **Agency and Empowerment** | % women not owning a house | *v745a* |
|  | % women not owning land | *v745b* |
|  | % women without own bank account | *s931* |
|  | % women without own mobile phone | *s932* |
|  | % women with no money to use on own | *s929* |
|  | % women not allowed to go to market alone | *s930a* |
|  | % women not allowed to visit health facility alone | *s930b* |
| **Healthcare Accessibility** | % women reporting distance to facility as a big problem | *v467d* |

*Note:* All indicators dichotomized: 1 = vulnerable, 0 = not vulnerable. Missing responses excluded from analysis.

#### Factor Analysis and SVI Construction

A principal component factor analysis was conducted on the 16 binary indicators (N = 102,331). Pre-analysis diagnostics confirmed model suitability (Table S1): the overall Kaiser Meyer Olkin (KMO) measure of sampling adequacy was 0.584, indicating moderate adequacy, and Bartlett’s test of sphericity was highly significant (p < 0.001), confirming that the correlation matrix was sufficiently distinct from an identity matrix. Variable-level KMO values ranged from 0.450 (*rel_minor*) to 0.795 (*dist_hf_prob*); all variables were retained as no value fell below the commonly used threshold of 0.50 (with the exception of *rel_minor* at 0.450, which was retained given its theoretical importance as a dimension of social marginalisation). The number of factors to retain was determined using two complementary criteria: (1) the eigenvalue-greater-than-one rule (Kaiser, 1960), and (2) visual inspection of the scree plot (Figure 1). Both criteria converged on six factors (Table S2). The six retained factors jointly explained **57.22%** of total variance. Varimax rotation with Horst normalization was applied; loadings below |0.30| were suppressed (Merenda, 1997). The rotated factor loading matrix is presented in Table 2.

**Table S2:** Kaiser Meyer Olkin (KMO) measures of sampling adequacy by variable, NFHS-5 (N = 102,331)

| **Variable** | **KMO** | **Assessment** |
| --- | --- | --- |
| Poor household (bottom 2 wealth quintiles) | 0.693 | Middling |
| Currently not working | 0.659 | Middling |
| Less than 10 years of education | 0.695 | Middling |
| Scheduled Caste/Tribe (SC/ST) | 0.705 | Middling |
| Religious minority (non-Hindu) | 0.450 | Miserable* |
| Widowed/divorced/separated | 0.637 | Middling |
| Age below 18 years | 0.670 | Middling |
| Rural residence | 0.701 | Middling |
| Does not own house | 0.509 | Miserable |
| Does not own land | 0.510 | Miserable |
| No own bank account | 0.711 | Middling |
| No own mobile phone | 0.701 | Middling |
| No money to use on own | 0.717 | Middling |
| Not allowed to go to market alone | 0.517 | Miserable |
| Not allowed to visit health facility alone | 0.518 | Miserable |
| Distance to health facility a big problem | 0.795 | Middling |
| **Overall KMO** | **0.584** | **Moderate** |

*Note:* KMO values: >0.90 = marvellous; 0.80-0.89 = meritorious; 0.70-0.79 = middling; 0.60-0.69 = mediocre; 0.50-0.59 = miserable; <0.50 = unacceptable (Kaiser, 1974)

*variable retained despite KMO < 0.50 on theoretical grounds (religious minority as a distinct axis of social marginalisation). Bartlett’s test of sphericity: χ² significant at p < 0.001.

**Table S3:** Eigenvalues from principal component factor analysis, unrotated solution (N = 102,331)

| **Factor** | **Eigenvalue** | **% Variance** | **Cumulative %** | **Retained** |
| --- | --- | --- | --- | --- |
| **1** | **2.154** | **13.46** | **13.46** | **✓** |
| **2** | **1.901** | **11.88** | **25.34** | **✓** |
| **3** | **1.649** | **10.31** | **35.65** | **✓** |
| **4** | **1.371** | **8.57** | **44.22** | **✓** |
| **5** | **1.085** | **6.78** | **51.00** | **✓** |
| **6** | **1.032** | **6.45** | **57.45** | **✓** |
| 7 | 0.948 | 5.92 | 63.37 | — |
| 8-16 | < 1.000 | 36.63 | 100.00 | — |

*Note:* Green shading indicates factors retained (eigenvalue > 1.0). Eigenvalue-greater-than-one criterion (Kaiser, 1960) and visual inspection of the scree plot (Figure 1) both supported retention of six factors. Unrotated eigenvalues are approximate, derived from the scree plot; exact values from the rotated solution appear in Table 2 of the main paper.

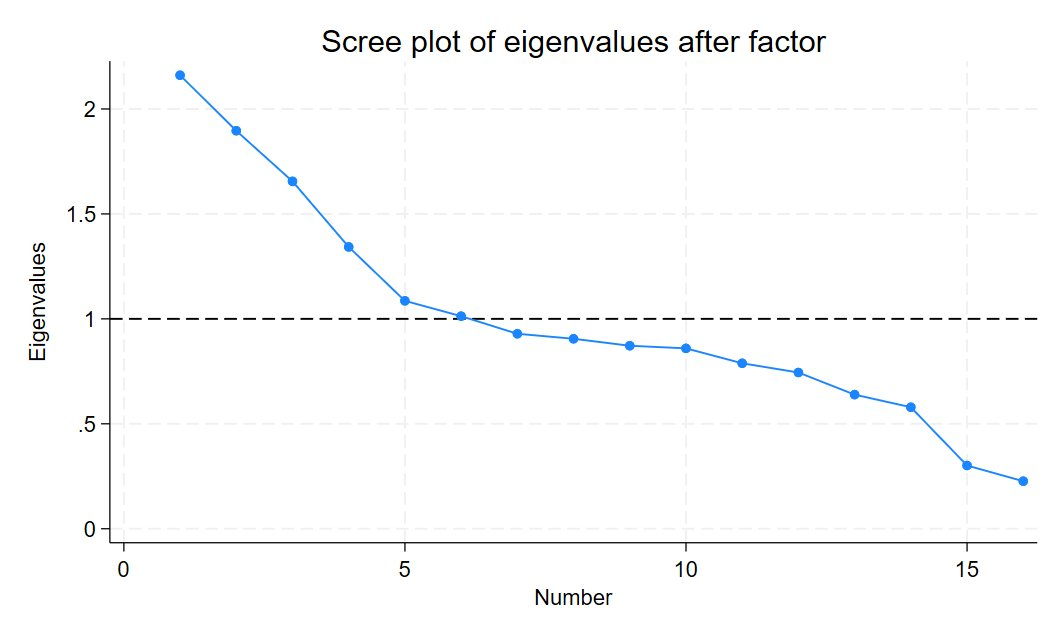

**Figure S1:** Scree plot of eigenvalues from principal component factor analysis, NFHS-5 women (N = 102,331), *Note:* Dashed line = eigenvalue of 1. Six factors retained above threshold.

**Table S4:** Rotated factor loading matrix (varimax, Horst normalization), N = 102,331

| **Variable** | **F1 Asset Ownership** | **F2 Socio-Econ. Deprivation** | **F3 Mobility Restriction** | **F4 Financial Exclusion** | **F5 Labour & Marital** | **F6 Social Marginalisation** | **Uniqueness** |
| --- | --- | --- | --- | --- | --- | --- | --- |
| Poor (bottom 2 wealth quintiles) | — | **0.718** | — | — | — | — | 0.431 |
| Currently not working | — | — | — | — | −0.537 | — | 0.613 |
| Less than 10 years of education | — | 0.412 | — | 0.323 | 0.489 | — | 0.481 |
| Scheduled Caste/Tribe (SC/ST) | — | 0.314 | — | — | — | **0.520** | 0.608 |
| Religious minority (non-Hindu) | — | — | — | — | — | **0.807** | 0.325 |
| Widowed/divorced/separated | — | — | — | — | **0.702** | — | 0.467 |
| Age below 18 years | — | — | — | **0.511** | — | — | 0.672 |
| Rural residence | — | **0.716** | — | — | — | — | 0.460 |
| Does not own house | **0.933** | — | — | — | — | — | 0.122 |
| Does not own land | **0.933** | — | — | — | — | — | 0.121 |
| No own bank account | — | — | — | **0.670** | — | — | 0.528 |
| No own mobile phone | — | 0.316 | — | **0.616** | — | — | 0.443 |
| No money to use on own | — | — | — | **0.520** | — | — | 0.598 |
| Not allowed to go to market alone | — | — | **0.917** | — | — | — | 0.154 |
| Not allowed to visit health facility alone | — | — | **0.916** | — | — | — | 0.156 |
| Distance to health facility a big problem | — | **0.510** | — | — | — | — | 0.667 |
| **Variance (eigenvalue)** | **1.778** | **1.743** | **1.704** | **1.586** | **1.257** | **1.087** |  |
| **% Variance explained** | **11.11%** | **10.89%** | **10.65%** | **9.91%** | **7.86%** | **6.79%** | **57.22%** |

*Note:* Loadings < |0.30| shown as- Bold values indicate loadings ≥ |0.50|. Uniqueness=variance not explained by retained factors.

The six factors were interpreted as:

- **Factor 1: Asset Ownership** (not owning house/land, loadings 0.93 each);
- **Factor 2: Socio-Economic Deprivation** (poverty, rural residence, low education, distance to facility);
- **Factor 3: Mobility Restriction** (not allowed to go to market/health facility alone, loadings ~0.92);
- **Factor 4: Financial Exclusion** (no bank account, no mobile, no money, young age);
- **Factor 5: Labour and Marital Vulnerability** (widowed/separated, negative loading on not working, reflecting economic compulsion among women in disrupted unions); and **Factor 6: Social Marginalisation** (religious minority 0.807, SC/ST 0.520).

Factor scores were estimated using the regression method. The composite SVI was constructed as a variance-weighted linear combination of the six factor scores:

*SVI = (11.11/57.22)×F₁ + (10.89/57.22)×F₂ + (10.65/57.22)×F₃ + (9.91/57.22)×F₄ + (7.86/57.22)×F₅ + (6.79/57.22)×F₆*

The raw SVI was rescaled to 0–10 and categorized into tertiles (least, moderately, and most vulnerable). The distribution is shown in Figure 2.

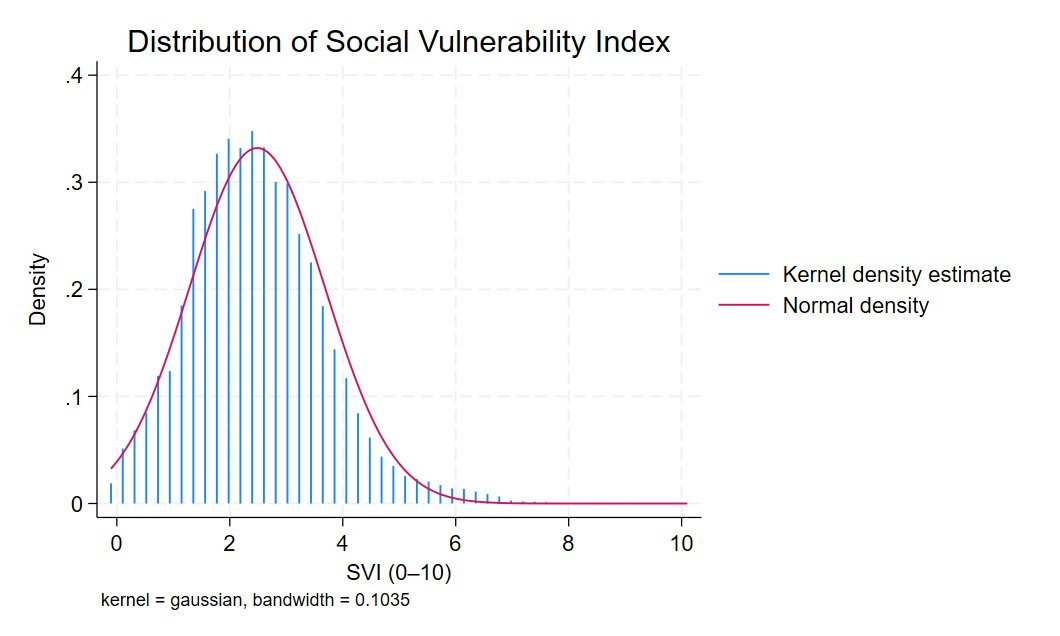

**Figure S2:** Kernel density estimate of the Social Vulnerability Index (0–10 scale), NFHS-5 (N = 102,331),

*Note:* Gaussian kernel; bandwidth = 0.1035. Pink curve = fitted normal distribution. Distribution is right-skewed; most women score between 2 and 4.

**Table S5**: State- and UT-level Social Vulnerability Index rankings, NFHS-5 (2019-21)

| **Rank** | **State/UT** | **Mean SVI**  **(0-10)** | **Vulnerability Category** |
| --- | --- | --- | --- |
| 1 | Goa | 1.88 | Least Vulnerable |
| 2 | Karnataka | 1.93 | Least Vulnerable |
| 3 | Puducherry | 1.96 | Least Vulnerable |
| 4 | Chandigarh | 2.07 | Least Vulnerable |
| 5 | Jammu & Kashmir | 2.08 | Least Vulnerable |
| 6 | Himachal Pradesh | 2.08 | Least Vulnerable |
| 7 | Sikkim | 2.08 | Least Vulnerable |
| 8 | Dadra & Nagar Haveli and Daman & Diu | 2.10 | Least Vulnerable |
| 9 | NCT of Delhi | 2.14 | Least Vulnerable |
| 10 | Tamil Nadu | 2.17 | Least Vulnerable |
| 11 | Kerala | 2.18 | Least Vulnerable |
| 12 | Haryana | 2.21 | Least Vulnerable |
| 13 | Punjab | 2.23 | Least Vulnerable |
| 14 | Telangana | 2.26 | Least Vulnerable |
| 15 | Andaman & Nicobar Islands | 2.31 | Least Vulnerable |
| 16 | Uttar Pradesh | 2.40 | Moderately Vulnerable |
| 17 | Uttarakhand | 2.41 | Moderately Vulnerable |
| 18 | Gujarat | 2.43 | Moderately Vulnerable |
| 19 | Manipur | 2.44 | Moderately Vulnerable |
| 20 | Jharkhand | 2.50 | Moderately Vulnerable |
| 21 | Ladakh | 2.51 | Moderately Vulnerable |
| 22 | Rajasthan | 2.57 | Moderately Vulnerable |
| 23 | Odisha | 2.59 | Moderately Vulnerable |
| 24 | Chhattisgarh | 2.61 | Moderately Vulnerable |
| 25 | Bihar | 2.62 | Moderately Vulnerable |
| 26 | Maharashtra | 2.63 | Moderately Vulnerable |
| 27 | Assam | 2.64 | Moderately Vulnerable |
| 28 | Andhra Pradesh | 2.64 | Moderately Vulnerable |
| 29 | Arunachal Pradesh | 2.67 | Moderately Vulnerable |
| 30 | Madhya Pradesh | 2.75 | Moderately Vulnerable |
| 31 | Lakshadweep | 2.89 | Most Vulnerable |
| 32 | Meghalaya | 3.03 | Most Vulnerable |
| 33 | Tripura | 3.03 | Most Vulnerable |
| 34 | West Bengal | 3.07 | Most Vulnerable |
| 35 | Mizoram | 3.09 | Most Vulnerable |
| 36 | Nagaland | 3.23 | Most Vulnerable |

*Note:* Mean SVI computed using sampling weights. Green = least vulnerable; yellow = moderately vulnerable; orange-red = most vulnerable.
